# Burden of hepatitis E virus infection in India: a population-based cross-sectional seroprevalence and modelling study

**DOI:** 10.64898/2026.12.14.26370406

**Authors:** Muthusamy Santhosh Kumar, V Saravanakumar, CP Girish Kumar, T Karunakaran, S Parvathi, Anchita Puri, Jeromie Wesley Vivian Thangaraj, Sriram Selvaraju, Kiran Rade, R Sabarinathan, Smita Asthana, Rakesh Balachandar, Sampada Dipak Bangar, Avi Kumar Bansal, Jyothi Bhat, Debjit Chakraborty, Vishal Chopra, Dasarathi Das, Kangjam Rekha Devi, Gaurav Raj Dwivedi, S Muhammad Salim Khan, M Sunil Kumar, Avula Laxmaiah, Major Madhukar, Amarendra Mahapatra, Talluri Ramesh, Chethana Rangaraju, Jyotirmayee Turuk, Suresh Yadav, Tarun Bhatnagar, Samiran Panda, Henrik Salje, Balram Bhargava, Manoj V Murhekar, ICMR serosurveillance group

## Abstract

**Background:** India accounts for about 25% of the estimated global hepatitis E virus (HEV) infections. Nationwide estimates of HEV seroprevalence and underlying force of infection are not available. Hence, we estimated the seroprevalence of HEV infection and estimated how the annual infection risk varies across the country.

**Methods:** We used leftover serum samples collected as part of a national COVID-19 serosurvey conducted between 14 June and 6 July 2021. The survey covered 70 randomly selected districts spread across 20 Indian states and one union territory. We tested serum samples from individuals aged six years and older for anti-HEV IgG antibodies. We estimated the overall seroprevalence and by age, gender, residence. Binary logistic regression models incorporating random intercepts at the village or ward level were fitted to account for clustering, with adjustment for design weights. We estimated the force of infection and the number of infections among non-pregnant and pregnant population using catalytic models.

**Findings:** Of the 28,741 serum samples tested for anti-HEV IgG antibodies, 5526 were seropositive. We estimated overall seroprevalence of 16.9% (95% CI: 15.7 - 18.0). Seroprevalence increased progressively with age, from 2.5% (95% CI: 2.1–3.1) among children aged 6–10 years to 16.2% (95% CI: 14.9–17.6) among adults aged 18–45 years, reaching 36.2% (95% CI: 33.9– 38.5) among those aged 46 years and older. Seroprevalence was lower in rural areas (15.3%, 14.1 - 16.5) than in urban non-slums (20.1%, 17.5 - 23.0) and urban slums (26.2%, 21.2 -31.9). Seropositivity by state ranged between 2.5% (1.7 - 3.6) in Kerala and 33.3% (27.2 - 40) in Madhya Pradesh. Using a serocatalytic model, we estimated an average force of infection of 0.007 (0.0068 - 0.0072) resulting in 8·84 million annual HEV infections (95% CI 8·64–9·04 million) in the non-pregnant population, of which 1·40 million (1·37–1·43 million) were symptomatic. In pregnant women, we estimated 115 252 annual infections (112 569–117 903), of which 22 411 (21 889–22 926) were symptomatic HEV infections.

**Interpretation:** The study found that one in six individuals has been exposed to HEV, with seroprevalence increasing with age and a higher prevalence observed in urban compared to rural areas. Substantial heterogeneity in seropositivity and number of infections was found across states with higher burden in the central and northern regions.

**Funding:** Gates foundation & Indian Council of Medical Research

**Research in context:** *Evidence before this study:* India accounts for about 25% of the estimated global hepatitis E virus (HEV) infections. We searched PubMed since the database inception until October 6, 2026 using the search terms: hepatitis E AND (seroprevalence OR prevalence OR IgG antibodies OR serosurvey) AND India. We identified 13 studies that estimated HEV seroprevalence. Of these, seven studies collected samples from patients attending health facilities, four were community-based surveys, and two were from schools or training centres. Sample sizes ranged from 95 to 3992, with the seroprevalence estimates varying widely from 4% to 63%. A global systematic review estimated a seroprevalence of 27.2% (95% CI: 19.3-35.8) in India. There is a lack of nationwide estimates of HEV seroprevalence and underlying force of infection. Hence, we tested the archived COVID-19 national serosurvey samples for HEV to estimate the seroprevalence, force of infection and number of infections in India and by state.

*Added value of this study:* The study analyzed 28,741 serum samples, collected from 70 districts across 21 Indian states for HEV. We estimated 16.9% of the Indian population had prior exposure to HEV. Seroprevalence increased with age, consistent with endemic transmission. Seroprevalence was significantly higher among males and those residing in urban areas, particularly slums. There was heterogeneity in seroprevalence across states, with the lowest in Kerala and higher levels in the central and northern regions of India. Using catalytic models, we estimated annual symptomatic HEV infection of 1.4 million in non-pregnant and 22 411 in pregnant women across the country. About half of the estimated infections are concentrated in the states of Uttar Pradesh, Bihar and Madhya Pradesh.

*Implications of all the available evidence:* Swachh Bharat Mission and the Jal Jeevan Mission aim to improve the sanitation and access to safe drinking water for every household in India. The study findings could help inform efforts to improve access to safe drinking water in areas with higher HEV seroprevalence. The age-specific seroprevalence estimates and national burden of HEV infection from our study could also serve as a baseline for evaluating the long-term impact of interventions targeting to improve the access to safe water.

## Introduction

Hepatitis E virus (HEV) is a hepeviridae that causes substantial amounts of liver disease around the world. Globally, an estimated 50.8 million (95% CI: 44.6-57.3) HEV infections occur annually, of which approximately 12.6 million (11.1-13.9) infections are estimated to occur in India.^1^ While most HEV infections cause self-limiting hepatitis, higher case fatality rates have been reported in pregnant women (15-25%)^2,3^ and in patients with pre-existing liver disease (70^%^)^4^.

HEV genotypes 1-4 account for the majority of human infections. In low-and middle-income countries, HEV1 and HEV2 are primarily transmitted through faecal contamination of drinking water, with humans serving as the reservoir. In contrast, in high income countries, HEV3 and HEV4 are predominantly transmitted through the consumption of contaminated animal products, with animals acting as their reservoir^5^.

The first HEV outbreak in India was retrospectively identified from samples collected during a 1955–56 outbreak in Delhi. Most HEV outbreaks reported in published literature were from urban areas and attributed to contamination of public drinking water supply systems caused by leaks or breaks in water pipelines. (Appendix p3-7) The laboratory surveillance data from the Virus Research and Diagnostic Laboratory Network (VRDLN) in India found that 8.5% of the 114, 005 patients with acute viral hepatitis tested positive for HEV either by PCR or IgM ELISA during the period 2014 to 2024. The test positivity was highest among patients aged between 18 and 30 years^6^. In addition, several hospital-based studies from tertiary care centers have reported HEV positivity ranging from 8.5% to 74.7% among patients with acute hepatitis. Across these studies, test positivity was high among adults aged 20-40 years. (Appendix p8-10)

The high levels of subclinical infection, coupled with limited access to confirmatory diagnostics, means the true infection burden in a population is rarely known. In this context, the testing for HEV-specific antibodies in population samples can provide an unbiased estimate of the underlying infection level. A systematic review of seroprevalence studies published up to 2019 estimated a global prevalence of IgG antibodies against HEV of 12.5% (95% CI: 10.4-14.7). The pooled estimate of anti-HEV IgG seroprevalence in India was 27.2% (CI: 19.3-35.8).^7^ Of the 13 Indian studies published between 1995-2018, seven analyzed samples collected from patients attending health facilities, four were community-based surveys and the remaining two collected samples from schools or training centers. Five studies included only adults, one was conducted only in children and the remaining studies enrolled both children and adults. Sample sizes ranged from 95 to 3992, with the seroprevalence estimates varying widely from 4% to 63%.^8–20^ (Appendix p11-12) There is a lack of population-based national level data on the seroprevalence of HEV infection in India.

During COVID-19 pandemic, the Indian Council of Medical Research conducted four rounds of community-based serosurveys during 2020–21 to monitor the spread of SARS-CoV-2 infection. We estimated the seroprevalence and force of infection for HEV using the achieved sera samples from the fourth COVID-19 serosurvey.

## Methods

### Study design and participants

The methods of the fourth round of the survey, aimed at estimating the seroprevalence of IgG antibodies against SARS-CoV-2 infection, are described elsewhere.^21,22^ The survey was conducted between 14 June and 6 July 2021. We randomly selected 70 districts spread across 20 Indian states and one union territory. In each district, we selected 10 clusters using probability proportion to population size method. The clusters are villages in rural and wards in urban areas. In each of the cluster, we enrolled 40 individuals with four children aged 6–9 years, eight individuals aged 10–17 years, and 28 adults aged 18 years or older. The number of individuals enrolled in each of these age group per cluster was based on the age structure of India’s population as per 2011 census. We stored the sera at -80 °C in a centralized lab at ICMR National Institute of Epidemiology, Chennai. All samples with adequate sera to were tested to estimate the prevalence of IgG antibodies against HEV infection.

The study protocol was approved by the Institutional Human Ethics committees of ICMR National Institute of Epidemiology for testing residual samples for IgG antibodies against HEV. (Ethics committee approval number NIE/IHEC/202308-06) During the fourth national COVID-19 serosurvey, written informed consent or assent was obtained from all participants including storage of specimens for future research.^22^

### Laboratory testing

We tested the serum samples for IgG antibodies against HEV using the WANTAI HEV-IgG ELISA (Beijing Wantai Biological Pharmacy Enterprise Co., Ltd., Beijing, China). The results were calculated by relating each specimen’s absorbance value to the cut-off value of the plate. Specimens with absorbance to cut-off values greater than or equal to 1.00 are considered seropositive, less than 1.00 are seronegative, and those between 0.9 and 1.1 are considered borderline. Borderline samples were retested using the same kit and classified as seropositive or seronegative based on the repeat results. Samples that remained borderline on repeat testing were considered negative. The sensitivity and specificity of the assay reported by the manufacturer was 99.08% and 99.9%.^23^ As part of laboratory quality assurance, we retested five percent of the samples using the same assay.

### Statistical analysis

We estimated the weighted seroprevalence of anti-HEV IgG antibodies with 95% confidence intervals. National seroprevalence estimates were calculated for four age groups (6–10, 11– 17, 18–45, and ≥46 years) and stratified by sex and place of residence (urban or rural). We estimated seroprevalence using binary logistic regression models with random intercepts to account for clustering at the village or ward level, incorporating design weights. The design weight for each participant was calculated as the inverse of their overall probability of selection, derived from the product of the sampling fractions for district selection and cluster selection within districts. Statistical analyses were performed using the lme4 package in R software. Agreement between the initial and repeat test results for samples selected for quality assurance was assessed using the intraclass correlation coefficient.

We estimated the force of infection using catalytic models. The force of infection was defined as the annual risk of HEV infection among susceptible individuals. We assumed a constant force of infection across the age. The constant-FOI model was fitted using a generalized linear model with a binomial likelihood and a complementary log-log link with the log of each individual’s age included as an offset. We fitted the model to the overall dataset and also to each state separately to estimate the force of infection with 95% confidence intervals.

Using the 2011 Census, we projected the national and state populations for 2021 by single year of age and sex, applying exponential growth rates. We categorized the population into pregnant and non-pregnant groups. To estimate the pregnant population among females aged 15 to 49 years, we used age-specific fertility rates from the Sample Registration System for 2021^24^ and multiplying with a factor of 0.77 to account for 40 weeks duration of pregnancy.^25^ We then applied force-of-infection estimates to calculate the number of infections among pregnant and non-pregnant populations at the national and state levels. Finally, we estimated the number of symptomatic hepatitis E virus (HEV) infections using the probability of symptomatic infection reported by Rein et al.^24^

### Role of the funding source

The study was funded by the Gates Foundation, which had no role in the study design, data collection, analysis, interpretation, or writing of the report.

## Results

We tested 28,741 serum samples for IgG antibodies against HEV. The participants included 15,036 (52.3%) females, 13,673 (47.6%) males and 32 (0.1%) intersex persons with the median age of 30 years (IQR 16-45). Of the study participants, 2,862 (10.0%) were aged 6–9 years; 5,759 (20.0%), 10–17 years; 12,430 (43.2%), 18–44 years; 5,483 (19.1%), 45–59 years; and 2,207 (7.7%), more than 60 years. The participants were enrolled from 700 clusters with 21,625 of them (75.2%) residing in rural areas.

The overall seroprevalence was 16.9% (95% CI: 15.7 - 18.0; 5,526 of 28,741 participants). with wide spatial heterogeneity between clusters ranging from 0% to 88%. Of the 700 clusters, none of the participants tested positive in 24 clusters, of which nine were from Kerala and eight from West Bengal. In 154 clusters, seropositivity of 30% or above was found, mostly in the northern and central regions. (Figure 1A, Appendix p13)

**Figure 1:**
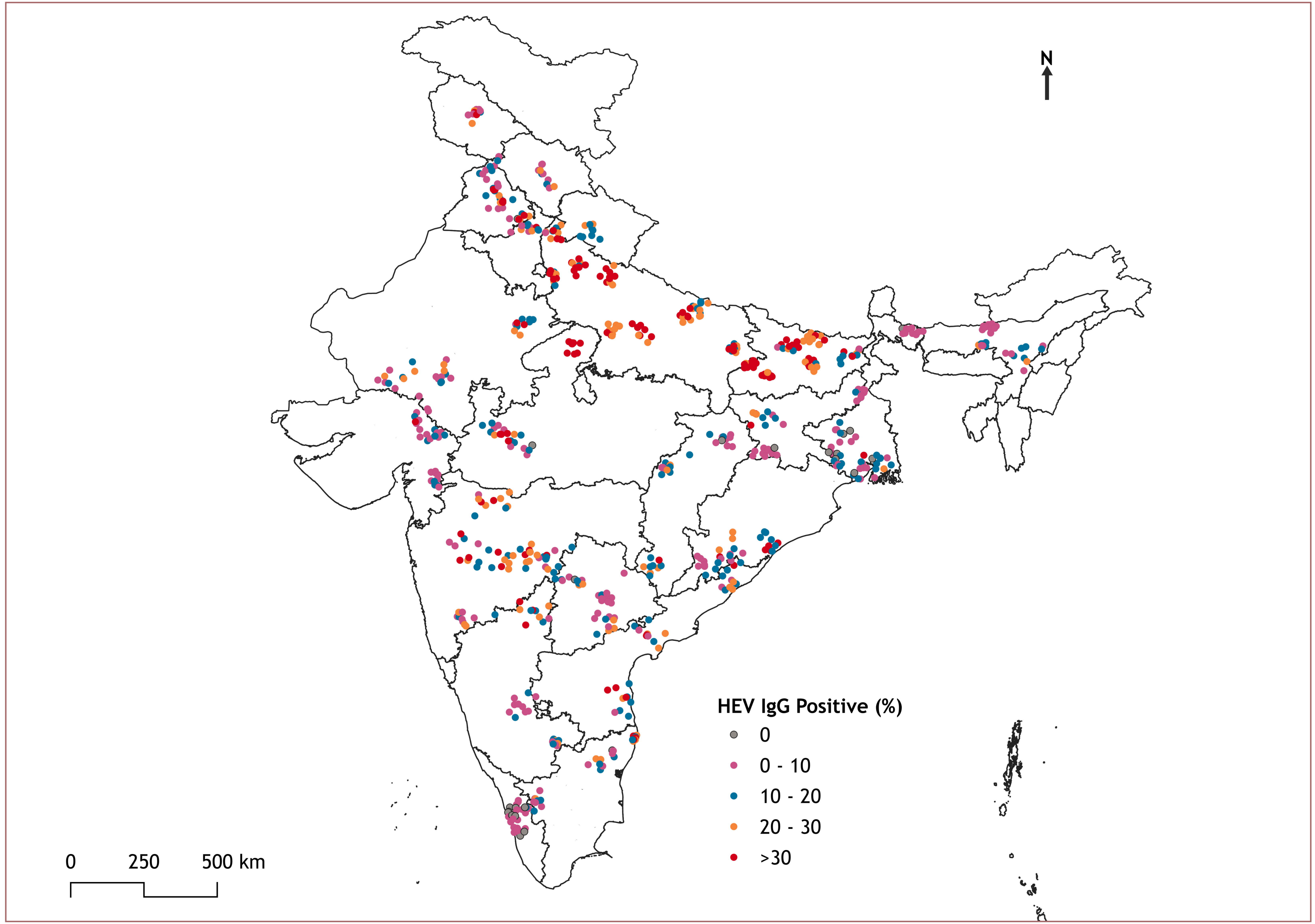
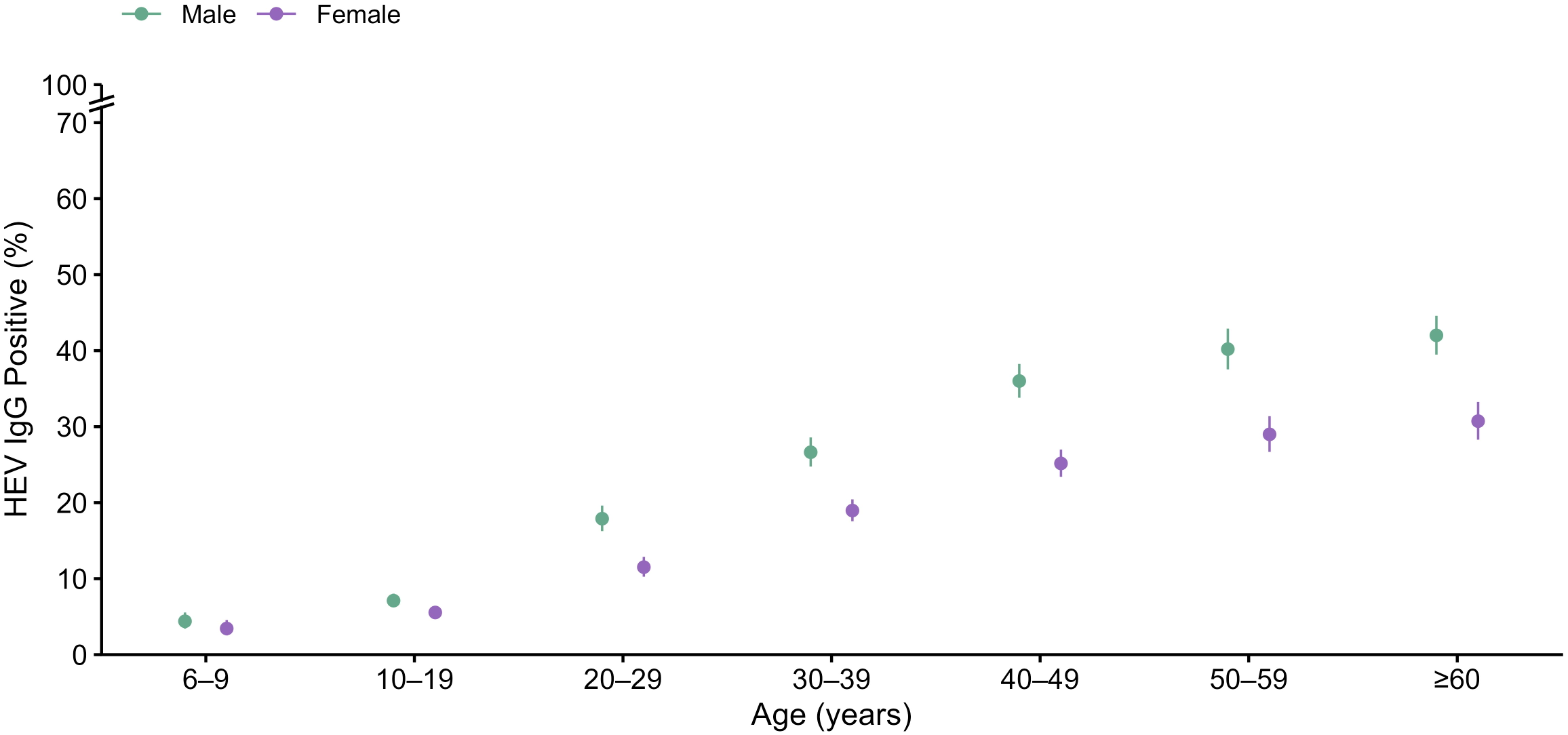
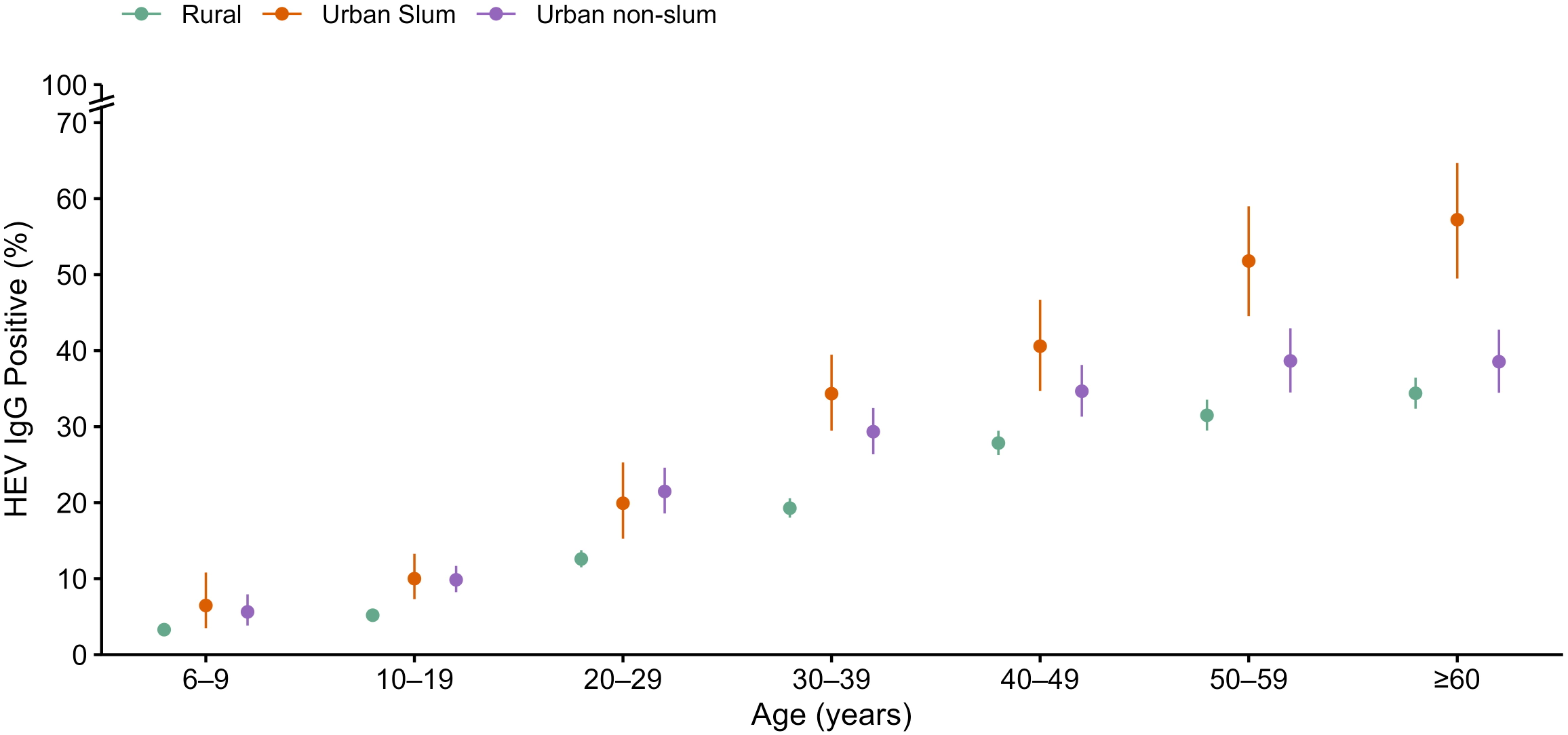
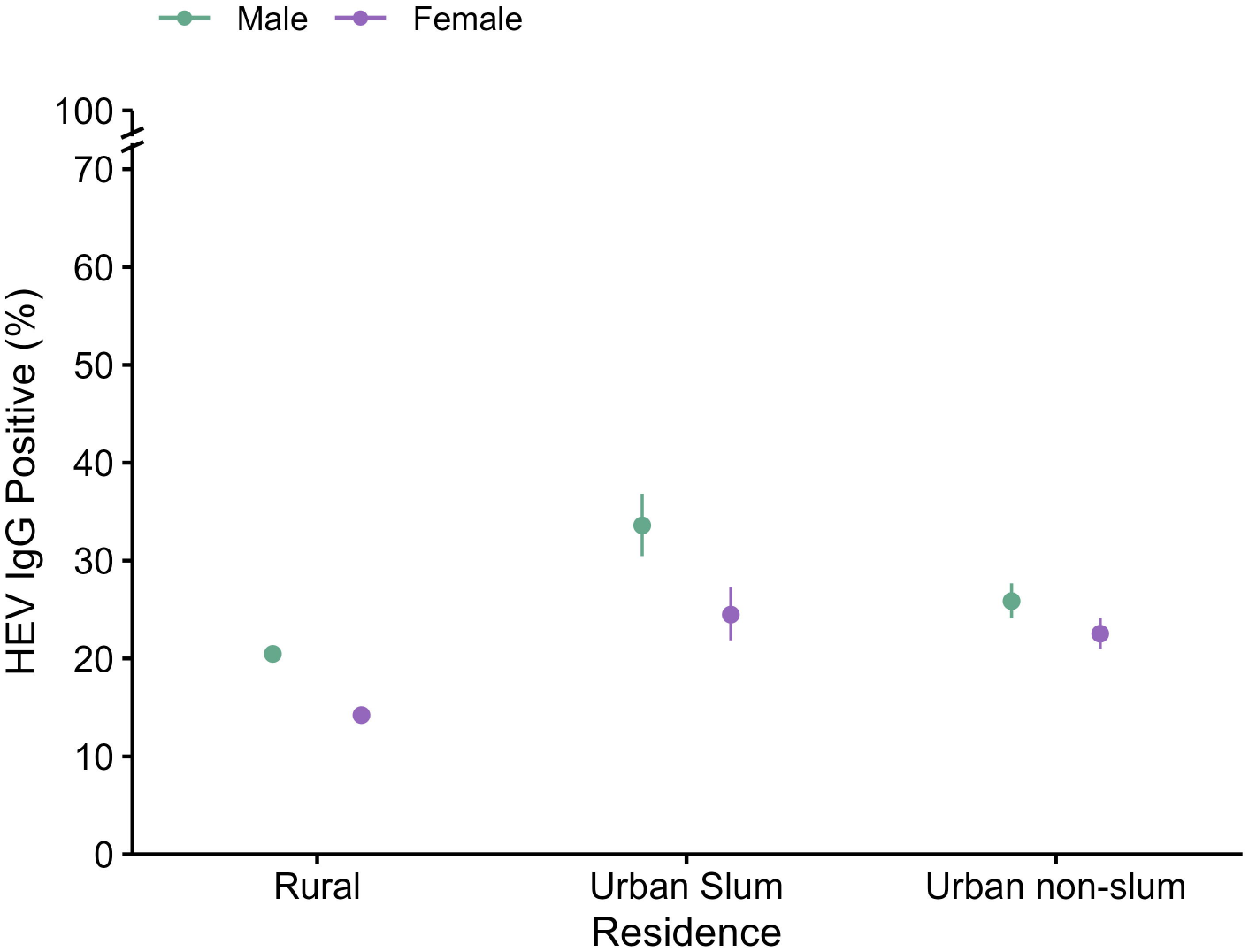
Hepatitis E virus seroprevalence. (A) Distribution of 700 sampled clusters and HEV seropositivity in each cluster (B) Seropositivity by age and gender (C) Seropositivity by age and residence (D) Seropositivity by gender and residence

Seroprevalence increased with age, from 2.5% (2.1 - 3.1) among children aged 6-10 years to 3.9% (3.4 - 4.5) among children aged 11-17 years, 16.2% (14.9 - 17.6) among adults aged 18-45 years and further to 36.2% (33.9 - 38.5) in adults aged more than 46 years. (Table 1, Figure 1B) Similar increase in seroprevalence by age was observed in all states. (Appendix p14-19) Seroprevalence was slightly higher among males (18.6%, 17.3 - 20.0) compared to females (15.3%, 14.2 - 16.4). Seroprevalence was lower in rural areas (15.3%, 14.1 - 16.5) than in urban non-slums (20.1%, 17.5 - 23.0) and urban slums (26.2%, 21.2 - 31.9). (Table 1, Figure 1 C). State-specific seropositivity varied widely, ranging from 2.5% (1.7 - 3.6) in Kerala to 33.3% (27.2 - 40) in Madhya Pradesh. (Table 2)

**Table 1:** Seroprevalence of hepatitis E virus infection in India by age, gender and residence, 2021.

|  | **Samples tested** | **Seropositive** | **Seroprevalence<br>% (95% CI)** |
|---|---|---|---|
| Overall | 28741 | 5526 | 16.9 (15.7 - 18.0) |
| Gender |  |  |  |
| Male | 13673 | 3040 | 18.6 (17.3 - 20.0) |
| Female | 15036 | 2480 | 15.3 (14.2 - 16.4) |
| Age in years |  |  |  |
| 6 – 10 | 3272 | 125 | 2.5 (2.1 - 3.1) |
| 11 – 17 | 5349 | 340 | 3.9 (3.4 - 4.5) |
| 18 – 45 | 13369 | 2715 | 16.2 (14.9 - 17.6) |
| > 46 | 6751 | 2346 | 36.2 (33.9 - 38.5) |
| Residence |  |  |  |
| Urban Slum | 1885 | 542 | 26.2 (21.2 - 31.9) |
| Non – Slum | 5231 | 1258 | 20.1 (17.5 - 23.0) |
| Rural | 21625 | 3726 | 15.3 (14.1 - 16.5) |

**Table 2:** Seroprevalence of hepatitis E virus infections by state in India, 2021.

| **State** | **Samples tested** | **Seropositive** | **Unweighted seroprevalence % (95% CI)** | **Weighted and model adjusted seroprevalence % (95% CI)** |
|---|---|---|---|---|
| **Andhra Pradesh** | 1246 | 258 | 20.7 (18.6 - 23) | 19.1 (15.3 - 23.5) |
| **Assam** | 1200 | 146 | 12.2 (10.4 - 14.1) | 13.0 (8.6 - 19.2) |
| **Bihar** | 2462 | 773 | 31.4 (29.6 - 33.3) | 28.7 (24.8 - 32.9) |
| **Chhattisgarh** | 1181 | 168 | 14.2 (12.4 - 16.3) | 7.5 (4.5 - 12.0) |
| **Gujarat** | 1218 | 122 | 10.0 (8.5 - 11.8) | 8.3 (5.1 - 13.3) |
| **Haryana** | 388 | 63 | 16.2 (12.9 - 20.2) | 15.8 (8.0 - 28.8) |
| **Himachal Pradesh** | 400 | 47 | 11.8 (9.0 - 15.2) | 3.2 (0.8 - 89.3) |
| **Jammu & Kashmir** | 410 | 66 | 16.1 (12.9 - 20.0) | 11.7 (2.3 - 42.4) |
| **Jharkhand** | 1227 | 141 | 11.5 (9.8 - 13.4) | 6.6 (1.4 - 25.9) |
| **Karnataka** | 1266 | 207 | 16.4 (14.4 - 18.5) | 14.7 (11.6 - 18.5) |
| **Kerala** | 1301 | 39 | 3.0 (2.2 - 4.0) | 2.5 (1.7 - 3.6) |
| **Madhya Pradesh** | 1225 | 395 | 32.2 (29.7 - 34.9) | 33.3 (27.2 - 40) |
| **Maharashtra** | 2458 | 529 | 21.5 (19.9 - 23.2) | 19.7 (16.9 - 22.7) |
| **Odisha** | 1215 | 225 | 18.5 (16.4 - 20.8) | 18.4 (13.6 - 24.5) |
| **Punjab** | 1577 | 358 | 22.7 (20.7 - 24.8) | 20.0 (16.5 - 24.1) |
| **Rajasthan** | 1217 | 201 | 16.5 (14.5 - 18.7) | 15.1 (11.6 - 19.5) |
| **Tamil Nadu** | 1252 | 216 | 17.3 (15.3 - 19.4) | 15.8 (12.6 - 19.7) |
| **Telangana** | 1365 | 159 | 11.7 (10.1 - 13.5) | 10.9 (7.7 - 15.1) |
| **Uttar Pradesh** | 3721 | 1182 | 31.8 (30.3 - 33.3) | 31.0 (27.8 - 34.2) |
| **Uttarakhand** | 400 | 71 | 17.8 (14.3 - 21.8) | 15.2 (6.7 - 31.1) |
| **West Bengal** | 2012 | 160 | 8.0 (6.9 - 9.2) | 7.2 (5.8 - 9.0) |

At the national level, we estimated the force of infection of 0.007 (95% CI: 0.0068, 0.0072). It means 0.7% of the susceptible Indian population is infected with HEV every year. The catalytic model reproduced the pattern of increasing seroprevalence by age with observed values falling within or near the model’s uncertainty intervals across all age groups. (Figure 2) The force of infection varied by state, ranging from 0.0009 (0.0007 - 0.0012) in Kerala to 0.0132 (0.0124 - 0.0139) in Uttar Pradesh. We estimated an average of 8,839,571 annual HEV infections (95% CI 8,636,123–9,040,565) in the non-pregnant population, of which 1,397,713 (1,367,060–1,427,904) were symptomatic, and 115,252 infections (112,569– 117,903) in the pregnant population, of which 22,411 (21,889–22,926) were symptomatic. About half of the estimated infections were concentrated in the northern and central Indian states of Uttar Pradesh, Bihar and Madhya Pradesh. (Table 3)

**Figure 2:**
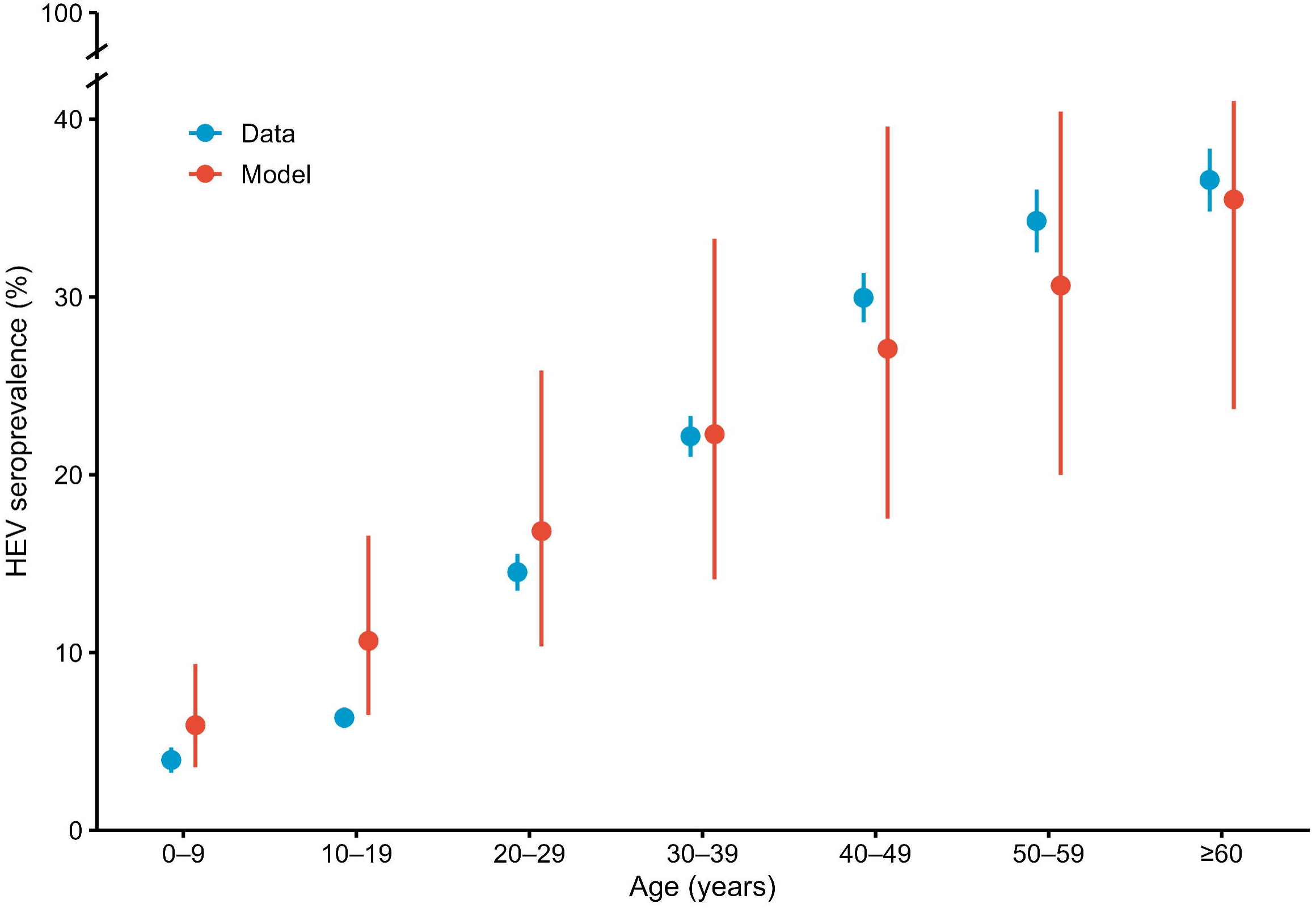
Data and model HEV seroprevalence by age group

**Table 3:** Force of infection, number of HEV infections and symptomatic infections among pregnant and non-pregnant populations in India by state, 2021.

| **State** | **Force of infection<br>(95% CI)** | **Pregnant Population** |  | **Non-Pregnant population** |  |
|  |  | **Number of HEV infections** | **Number of symptomatic HEV infections** | **Number of HEV infections** | **Number of symptomatic HEV infections** |
|---|---|---|---|---|---|
| India | 0.007 (0.0068 - 0.0072) | 115 252 (112 569 – 117 903) | 22 411 (21 889 – 22 926) | 8 839 571 (8 636 123 – 9 040 565) | 1 397 713 (1 367 060 – 1 427 904) |
| Andhra Pradesh | 0.0079 (0.0069 - 0.0089) | 4031 (3654 - 4434) | 782 (709 - 860) | 358 775 (326 790 – 392 601) | 59 587 (54 505 – 64 890) |
| Assam | 0.0043 (0.0037 - 0.0051) | 2330 (2018 - 2682) | 453 (392 - 521) | 162 079 (140 501 – 186 387) | 25 890 (22 523 – 29 648) |
| Bihar | 0.0130 (0.0121 - 0.0139) | 20 490 (19 566 – 21 420) | 3994 (3814 - 4174) | 1 368 678 (1 300 217 – 1 439 052) | 187 876 (179 610 – 196 196) |
| Chhattisgarh | 0.0053 (0.0046 - 0.0062) | 2253 (1974 - 2563) | 436 (383 - 496) | 151 944 (133 292 – 172 663) | 23 892 (21 045 – 27 020) |
| Gujarat | 0.0034 (0.0029 - 0.0041) | 3102 (2636 - 3639) | 604 (513 - 708) | 242 247 (206 288 – 283 580) | 39 530 (33 758 – 46 117) |
| Haryana | 0.0055 (0.0043 - 0.0071) | 2046 (1648 - 2517) | 398 (321 - 490) | 147 684 (119 290 – 181 203) | 23 588 (19 174 – 28 702) |
| Himachal Pradesh | 0.0039 (0.0029 - 0.0051) | 305 (235 - 391) | 59 (46 - 76) | 29 061 (22 555 – 37 074) | 4871 (3798 - 6176) |
| Jammu & Kashmir | 0.0052 (0.0041 - 0.0066) | 714 (580 - 872) | 140 (114 - 171) | 81 938 (66 345 – 100 421) | 12 250 (9998 – 14 859) |
| Jharkhand | 0.0039 (0.0034 - 0.0047) | 2187 (1883 - 2531) | 425 (366 - 491) | 154 613 (133 161 – 179 027) | 23 541 (20 350 – 27 138) |
| Karnataka | 0.0065 (0.0057 - 0.0074) | 5141 (4591 - 5739) | 1002 (895 - 1118) | 430 452 (385 830 – 478 574) | 71 501 (64 344 – 79 128) |
| Kerala | 0.0009 (0.0007 - 0.0012) | 281 (207 - 381) | 55 (40 - 74) | 32 619 (24 063 – 44 075) | 5555 (4103 - 7493) |
| Madhya Pradesh | 0.0127 (0.0115 - 0.0140) | 13 793 (12 886 – 14 716) | 2676 (2500 - 2854) | 871 327 (813 200 – 931 111) | 131 502 (123 616 – 139 400) |
| Maharashtra | 0.0079 (0.0073 -0.0087) | 9696 (9061 - 10359) | 1885 (1761 - 2013) | 881 913 (826 158 – 939 976) | 143 902 (135 244 – 152 828) |
| Odisha | 0.0066 (0.0058 - 0.0075) | 3383 (3036 - 3759) | 659 (591 - 732) | 292 167 (262 981 – 323 575) | 47 361 (42 815 – 52 192) |
| Punjab | 0.0078 (0.0070 - 0.0086) | 2235 (2057 - 2423) | 436 (402 - 473) | 221 493 (204 428 – 239 404) | 36 830 (34 117 – 39 644) |
| Rajasthan | 0.0061 (0.0053 - 0.0071) | 6907 (6143 - 7741) | 1340 (1192 - 1502) | 449 436 (399 583 – 504 106) | 68 720 (61 373 – 76 679) |
| Tamil Nadu | 0.0056 (0.0049 - 0.0064) | 4324 (3857 - 4834) | 843 (752 - 943) | 431 249 (386 338 – 479 911) | 72 438 (65 110 – 80 304) |
| Telangana | 0.0041 (0.0035 - 0.0048) | 1955 (1696 - 2246) | 381 (331 - 438) | 165 111 (143 720 – 188 993) | 27 956 (24 398 – 31 903) |
| Uttar Pradesh | 0.0132 (0.0124 - 0.0139) | 38 188 (36 800 – 39 580) | 7430 (7161 - 7700) | 2 572 222 (2 473 098 – 2 672 978) | 385 616 (372 321 – 398 927) |
| Uttarakhand | 0.0058 (0.0046 - 0.0073) | 727 (596 - 878) | 142 (116 - 171) | 62 938 (51 697 – 75 999) | 10 041 (8300 – 12 028) |
| West Bengal | 0.0028 (0.0024 - 0.0032) | 2883 (2495 - 3325) | 555 (480 - 640) | 298 742 (259 293 – 343 480) | 50 450 (43 864 – 57 886) |

As part of quality assurance, we randomly selected and tested 1443 samples using the WANTAI HEV-IgG ELISA. We found 97.8% of the results were concordant. The intraclass correlation coefficient of 0.98 (95%CI: 0.97, 0.98) indicating good agreement between the initial and repeat results. (Appendix p20)

## Discussion

Using archived serum samples from a national COVID-19 serosurvey, we found that one in six individuals in India had prior exposure to HEV. Seroprevalence increased with age, suggesting an endemic pattern of transmission. It was higher among males and in urban areas. There was heterogeneity in seropositivity across states, with the lowest in Kerala and higher levels in the central and northern regions of India. Using catalytic force-of-infection models, we estimated nine million annual HEV infections in the country.

Our national estimate was lower than the pooled seroprevalence estimate of 27.2% reported from seven Indian studies included in previous systematic review. The earlier studies were conducted during 2001-2008 differed substantially in age distribution, study settings, included health facility based and other selected populations in addition to the community-based samples. They also used different serological assays, an important source of heterogeneity in HEV seroprevalence estimates.^7^

The increase in anti-HEV IgG seroprevalence with age was one of the most notable findings of our study. The seroprevalence remained below 5% among individuals younger than 18 years but increased to 16.2% among adults aged 18–45 years and to 36.2% among older adults. Models that assumed a constant force of infection were able to accurately recover this pattern of seropositivity by age, suggesting long term and stable endemicity of HEV across the population.

Nevertheless, anti-HEV IgG seropositivity and the resulting estimates of the force of infection varied considerably across the geographic areas included in the survey, with higher estimates observed among individuals sampled from Madhya Pradesh (33.3%), Uttar Pradesh (31%), and Bihar (28.7%), and lower estimates among those sampled from Kerala (2.5%).

These differences could be on account of variations in the past exposure to unsafe water and inadequate sanitation. Urbanization, population density, socioeconomic conditions, and previous outbreaks may also have contributed to these differences. However, the parent COVD-19 serosurvey was designed to provide national rather than state-specific estimates. Only a few districts were selected from each state. The observed differences should therefore not be interpreted as definitive estimates of HEV seroprevalence for individual states.

Nevertheless, the geographic heterogeneity observed in our study warrants further investigation through appropriately designed state- and district-level serosurveys incorporating information on water, sanitation, and other potential risk factors of HEV transmission.

The higher seroprevalence observed in urban slum areas (26.2%) compared with rural areas (15.3%) may reflect differences in exposure to contaminated drinking water and sanitation conditions. In our review of published HEV outbreaks in India, 19 of the 21 outbreaks occurred in urban or semi-urban areas, and many were associated with sewage contamination of drinking water supplies following damage to water pipelines (appendix). These observations support the plausibility of greater HEV exposure in urban settings. However, because our survey did not collect detailed information on drinking-water sources, sanitation, or sewage exposure, we could not directly assess the factors underlying the observed urban–rural differences.

National serosurveys in neighbouring countries have reported comparable HEV seroprevalence estimates of 20% (95% CI: 17–24%) in Bangladesh^26^ and 20.8% (95% CI: 19.5–22.2%) in Nepal^27^. Similar to our study findings, seroprevalence increased with age and was higher among males in Nepal and Bangladesh. The Bangladesh study also found higher seroprevalence in urban areas, consistent with our findings, whereas the study from Nepal observed no difference between rural and urban areas.

The data from India’s Virus Research and Diagnostic Laboratory Network showed that the HEV test positivity among patients with acute viral hepatitis declined from 17.2% during 2014–2017 to 4.7% during 2022–2024. The decline in test positivity was observed across all age groups.^6^ Although, changes in test positivity among patients with acute hepatitis cannot establish temporal changes in population incidence, the observed decline could be due to reduction in HEV transmission. Improvements in sanitation and access to safe drinking water, driven by initiatives such as the Swachh Bharat Mission and the Jal Jeevan Mission may have contributed to such a reduction^28^. Nevertheless, our survey provides a useful epidemiological baseline against which future surveys using comparable sampling methods and laboratory assays could be assessed. Repeat surveys, especially among children and younger adults, could be useful for detecting changes in the force of HEV infection overtime.

Our study has a few limitations. First, the survey was designed to generate national rather than state-level estimates of anti-HEV seroprevalence. Hence, geographic differences in the seroprevalence between sampled states and districts should be interpreted cautiously. Second, only Assam was included among the eight north-eastern states because of logistical challenges during the COVID-19 pandemic, which may have affected the representativeness of our data for northeast India. Third, our survey did not include children aged below six years, limiting our ability to characterize HEV exposure during early years of life. Fourth, as the parent serosurvey was designed to estimate COVID-19 seroprevalence, detailed information on drinking-water sources, sanitation, socioeconomic conditions, and other potential determinants of HEV infection was unavailable. As a result, we were unable to identify risk factors associated with HEV seropositivity. We assessed the correlation between HEV seroprevalence and household access to toilet facilities and the human development index. Finally, the presence of anti-HEV IgG indicates previous exposure but cannot identify the timing of infection. Waning of detectable antibodies may lead seroprevalence to underestimate cumulative lifetime infection.

In conclusion, about one in six individuals aged six year or more in the surveyed population had been exposed to HEV. The seroprevalence increased with age and was higher in urban areas, especially urban slums. We also observed substantial heterogeneity in seropositivity across states with higher burden of infections in the central and northern regions. These findings could help inform efforts to improve access to safe drinking water in areas with higher HEV seroprevalence.

### ICMR serosurveillance group

Indian Council of Medical Research, New Delhi (Alka Turuk, A. M. Khan); ICMR National Institute for Research in Tuberculosis, Chennai, Tamil Nadu (Nivethitha N. Krishnan, Aby Robinson, Nivetha Srinivasan, Rushikesh Andhalkar, Anshuman Chaudhury, Prathiksha Giridharan, V. G. Vinoth Kumar, K. Nagbhushanam, Krithikaa Sekar, Surabhi Yadav, Chandrasekaran Padmapriyadarshini); ICMR National Institute for Implementation Research on Non-Communicable Diseases, Jodhpur, Rajasthan (P. K. Anand, Vikas Dhikav, Ramesh Kumar Sangwan, Mahendra Thakor); ICMR National Institute of Nutrition, Hyderabad, Telangana (Nimmathota Arlappa, Babu Jagjeevan, Hemalatha Rajkumar); Government Medical College, Srinagar, Srinagar, Jammu and Kashmir (Khalid Bashir, Inaamul Haq, Mariya Amin Qurieshi), ICMR National Institute of Research in Tribal Health, Jabalpur, Madhya Pradesh (Praveen K Bharti , Pushpendra Singh,); ICMR Regional Medical Research Centre, Bhubaneswar, Odisha (Debdutta Bhattacharya, Srikanta Kanungo, Jaya Singh Kshatri, Subrata Kumar Palo, Sanghamitra Pati); ICMR Regional Medical Research Centre, Gorakhpur, Uttar Pradesh (Rajni Kant, Hirawati Deval, Niraj Kumar, Rajeev Singh, Sthita Pragnya Behera, Ashok Kumar Pandey); State TB Training and Demonstration Centre, Patiala, Punjab (Ashrafjit S. Chahal); ICMR National Institute for Research in Bacterial Infections, Kolkata, West Bengal (Alok Kumar Deb, Shanta Dutta); ICMR National Institute of Occupational Health, Ahmedabad, Gujarat (Sarang Dhatrak, Ankit Viramgami, Amit Chakrabarti); State TB Training and Demonstration Centre, Ranchi, Jharkhand (Rakesh Dayal, Anindya Mitra); State TB Training and Demonstration Centre, Thiruvananthapuram, Kerala (Arshad Kalliath); ICMR National Institute of Epidemiology, Chennai, Tamil Nadu (Anbarasi K, Senthil Kumar M, Sreelakshmy T N, Neelima Devi Akula, Bhuvaneswari A, S Dhanapriya Vadhani, Monisha A, M Pavithra); ICMR National Institute of Cancer Prevention and Research, Noida, Uttar Pradesh (Prashant Kumar Singh, Shalini Singh); ICMR National JALMA Institute for Leprosy & Other Mycobacterial Diseases, Agra, Uttar Pradesh ( Hari Bhan Singh, Agam Jain,); Lady Willingdon State TB Centre, Bengaluru, Karnataka (A. R. Nirmala); ICMR National Institute of Translational Virology and AIDS Research, Pune, Maharashtra (Seema Sahay); ICMR Regional Medical Research Centre, N. E. Region, Dibrugarh, Assam (Kanwar Narain); National Tuberculosis Institute, Bangalore, Karnataka (Somashekar Narasimhaiah): (ICMR Rajendra Memorial Research Institute of Medical Sciences, Patna, Bihar (Krishna Pandey)

## Data Availability

The de-identified datasets, data dictionary used for analysis can be accessed from Harvard Dataverse repository using the link https://doi.org/10.7910/DVN/0MWZWZ.

## Contributors

MVM, TB, BB, KR, MSK, JSVT, SS, VS, and RS designed and coordinated the fourth COVID-19 serosurvey. MSK and MVM developed the proposal and acquired funding. SA, RB, SDB, AKB, JB, DC, VC, DD, KRD, GRD, AJ, SMSK, MSK, AL, MM, AM, TR, CR, JT, and SY led the data and blood sample collection with support from the authors listed in the ICMR serosurveillance group. VS, SP, RS, MSK and MVM accessed and verified the data. VS, AP and HS did mathematical modelling. RS did data management. CPG and TK coordinated the laboratory testing. VS and SP did the data analysis. MSK and MVM wrote the first draft of the manuscript. All authors reviewed and approved the final draft of the manuscript.

## Declaration of Interests

We declare no competing interests

## Acknowledgements

We gratefully acknowledge funding support from the Gates Foundation through the grant ’Hepatitis A and E Serology in India’ (Grant No. INV-061604). We thank the Epidemiology and Surveillance Working Group of the ICMR COVID-19 National Task Force for their technical guidance in the development of survey methods and oversight. We extend our thanks to the survey teams for their dedicated fieldwork during the COVID-19 pandemic, as well as the WHO Country Office for India, state and district health officials, and primary healthcare staff for their coordination of field operations. We thank Beijing Wantai Biological Pharmacy Enterprise Co., Ltd for donating HEV IgG ELISA test kits and Immunoshop India Pvt Ltd for their support in logistics. We also thank Aravind Krishnan AL, and S. Banupriya for support in laboratory testing and Vettrichelvan V for his assistance in preparing the map.

## Notes

### Competing Interest Statement

The authors have declared no competing interest.

### Author Declarations

The study protocol was approved by the Institutional Human Ethics committees of ICMR National Institute of Epidemiology for testing residual samples for IgG antibodies against HEV. (Ethics committee approval number NIE/IHEC/202308-06)

