## Supplementary appendix for "Burden of hepatitis E virus infection in India: a population-based cross-sectional seroprevalence and modelling study"

**Table of Contents	Page No.**

1. Table 1: Profile of hepatitis E virus (HEV) outbreaks reported in the literature from India...……… 3-7
2. Table 2: Hospital-based studies on acute viral hepatitis patients tested for IgM antibodies/RNA against hepatitis E in India……………………………..…………………………………………...………...8-10
3. Table 3: Profile of studies on seroprevalence of IgG antibodies against hepatitis E virus (HEV) infection in India…………………………………………………………………………………….11-12
4. Figure 1: Seropositivity of hepatitis E virus infection in India by state, 2021…………………………13
5. Figure 2: Age-specific seroprevalence curve by state……………………………………….….…..14-19
6. Table 4: Quality assurance of laboratory testing …..…………………………….………………..……20
7. Table 5: National Family Health Survey data on sanitation and Human Development Index (HDI) score………………………………………………………………………………………………….…21
8. Table 6: Comparison of demographic characteristics of the study population with the 2011 census data……………………………………………………………………………………………………...22

**Table 1: Profile of hepatitis E virus (HEV) outbreaks reported in the literature from India**

| **Author/ year of publication** | **Year of investigation** | **Location** | **Residence** | **# cases** | **Investigation findings** |
| --- | --- | --- | --- | --- | --- |
| Naik SR 1992 | 1990-1991 | Kanpur, Uttar Pradesh | Urban | ~79,000 | - Of the 3666 persons surveyed, 138 had icteric hepatitis - 80% of cases belonged to 10-39 years age group - 107 of the 138 cases were first in their families - High attack rate in wards have mixture of river Ganges and tubewells compared to those supplying water only through tubewells |
| Arora NK 1999 | 1996 | Delhi | Trekking group | 20 | - Mean age 13.4 years - 17 of 20 had clinical symptoms - All 20 were positive for HEV IgM |
| Shankar P 2008 | 2006 | Kurukshetra, Haryana | Urban | 160 | - Most cases belong to the 10-30 years of age - 26 of 30 samples positive for HEV IgM - Leakage of water pipes crossing open drains led to contamination |
| Rai RR 2008 | 2006 | Khanpur town (Jhalawar district), Rajasthan | Urban | 859 | - Most patients in the 15-30 years age group - Five deaths reported - 2 of 39 pregnant women died - Multiple family members developed jaundice at the same time |
| Bali S 2008 | 2006 | Mandi Gobindgarh, Punjab | Urban | 3170 | - Highest attack rate in the 20–29-year age group; Mean age (SD) was 28.8 (13.9) years - 21 of 22 samples tested positive for HEV IgM - Leakage in water pipes leading to fecal contamination |
| Sailaja B 2008 | 2005 | Hyderabad, Telangana | Urban | 1611 | - Highest attack rate in 20-44 years and male - Attack rate was higher in neighborhood blocks supplied by water supply lines that crossed open drains - CFR- 0.2% (three deaths) |

| **Author/ year of publication** | **Year of investigation** | **Location** | **Residence** | **# cases** | **Investigation findings** |
| --- | --- | --- | --- | --- | --- |
| Martolia HCS 2009 | 2005 | Mehragaon village in Nainital district of Uttarakhand | Rural | 205 | - Highest attack rate in 15-44 years age group - 21 of 23 sera samples were positive for HEV IgM - Source of the outbreak was untreated water from an unprotected spring |
| Banerjee A 2005 | 2002 | Army regimental training centre, Central India | Urban | 265 | - Most cases were in 17-20 years age group - Two leaks in water pipelines while passing though sewage contaminated |
| Swain SK 2009 | 2004 | Baripada, Odisha | Urban | 538 | - Highest attack rate in 15-44 years age group - 5 deaths reported (CFR-0.93) - 47 of 48 sera tested positive for HEV IgM - One pregnant woman had a still birth delivery - Interruption in treatment of water supply system |
| Vivek R 2010 | 2008 | Nellore, Andhra Pradesh | Urban | ~23,915 | - 152 of the 2685 surveyed individuals reported jaundice - Highest attack rate in 16-45 years - 2 of 152 died - 80 of the 100 blood samples tested positive for HEV IgM - Sequence data showed strains belong to Genotype 1 subtype A - Contaminated municipal water was identified as source |
| Chauhan NT 2010 | 2008 | Ahmedabad, Gujarat | Urban | 233 | - Attack rate was highest in 20-29 years - A higher incidence rate was observed among those who were exposed to leaking pipelines compared to unexposed |

| **Author/ year of publication** | **Year of investigation** | **Location** | **Residence** | **# cases** | - **Investigation findings** |
| --- | --- | --- | --- | --- | --- |
| Singh MP 2016 | 2012 | Nawanshahar and Palsora, Punjab | Rural | 60 | - Mean age of cases was 30.48±14.58 years - Caused by HEV genotype 1, subtype 1a - Phylogenetic analysis of HEV strains from sewage, tap water, and hepatitis patients attributed the outbreak to the sewage contamination of drinking water |
| Dwibedi B 2018 | 2014 | Sambalpur, Odisha | Urban | 2954 | - Attack rate was highest among 15–44 years - Of the 56 blood samples tested for HEV IgM antibodies, 41 (73.2%) were positive - Of the 22 acute phase samples, 12 were positive for HEV RNA - Sequence data showed strains belonged to Genotype 1, subtype A - Contamination of sewerage water with the domestic water supply |
| Gurung S 2018 | 2012 | Gangtok, Sikkim | Urban | 84 | - Most cases belonged to 21-30 years - 29 of 84 were positive for HEV |
| Kumar T 2019 | 2013 | Amritsar, Punjab | Urban | 159 | - Highest attack rate in the 15–35-year age group - Contaminated water supply due to a break in pipes |
| Tripathy AS 2019 | 2015-16 | Shimla, Himachal Pradesh | Urban | ~1100 | - 48 of 57 samples tested positive for HEV IgM - HEV genotype 1 - Water samples collected from the source of the municipal water supply were positive for HEV |

| **Author/ year of publication** | **Year of investigation** | **Location** | **Residence** | **# cases** | **Investigation findings** |
| --- | --- | --- | --- | --- | --- |
| Sharma S 2019 | 2016 | North India | Military training centre | 172 | - Median age was 21 years - 167 of 172 were positive for HEV IgM - Consumption of juice mixed with contaminated ice |
| Malhotra B 2020 | 2014 | Jaipur, Rajasthan | Urban | 106 | - 84 of 106 were positive for HEV IgM - 70 of 84 cases were among adults; the mean age was 28 years - 1 of 39 pregnant women died due to hepatitis - Cases were clustered in areas where the municipal water supply crossed open drains, leading to contamination - All the isolates were found to be genotype IA |
| Kankaria A 2020 | 2016-17 | Chandigarh, Punjab | Semi-urban | 141 | - 85.1% were reactive for HEV, 12.8% for HAV and the rest for both - Of the three pregnant women positive for HEV, one had a miscarriage - High attack rate in 10-14 years |
| Tripathy AS 2020 | 2019 | Bhandegaon, Yavatmal, Maharashtra | Rural | 318 | - Mean age was 33.7 years - 22 of 49 samples were positive for HEV IgM - HEV 1 genotype was isolated |
| Mehta N 2021 | 2018 | Jamshedpur,  Jharkhand | Urban | 584 | - Hospital-based investigation - 354 of 584 were positive for HEV IgM - Mean age was 39 years - Three deaths reported of 354 HEV tested positive - Water samples from the affected area tested positive for HEV genotype 1 virus |

**Table 2: Hospital-based studies on acute viral hepatitis patients tested for IgM antibodies/RNA against hepatitis E in India**

| **R.No** | **Author/Year of publication** | **Location** | **# Acute viral hepatitis cases included (N)** | **# positive for HEV (n)** | **% positive for HEV (n/N)*100** | **Remarks** |
| --- | --- | --- | --- | --- | --- | --- |
| 1 | Das K 2000 | New Delhi | 75 | 40 | 53.3 | 57.5% of cases were in the age group of 20-40 years. |
| 2 | Kaur R 2002 | New Delhi | 306 | 63 | 20.6 | HEV seropositivity was high among adults. |
| 3 | Mishra B 2003 | Bengaluru, Karnataka | 569 | 107 | 18.8 | HEV seropositivity was high in patients >21 years of age. Of the 10 pregnant women with HEV infection, 1 died, 5 had intrauterine death, and 3 had preterm delivery. |
| 4 | Chadha MS 2003 | Pune, Maharashtra | 1994-1997: 132  1978-1981: 111 | 1994-97: 56  1978-1981: 79 | 1994-97: 42.4  1978-1981: 71.2 | HEV is a major cause of sporadic acute and fulminant hepatitis |
| 5 | Kumar S 206 | Kurali and Mansa, Punjab | 116 | 68 | 58.6 | Majority were adults. Pregnancy was uneventful in five women with HEV infection. |
| 6 | Vivek R 2013 | Vellore, Tamil Nadu | 94 | 9 | 9.6 | 80 of the 144 sewage samples were positive for HEV RNA.  HEV sequences belonged to genotype 1. |
| 7 | Jain P 2013 | Lucknow, Uttar Pradesh | Children: 143  Adults: 124 | Children: 14  Adults: 34 | Children: 9.8  Adults: 27.4 | HEV was the most common cause of acute hepatic failure particularly in adults |
| 8 | Chandra NS 2014 | Kolkata, West Bengal | 285 | 117 | 41 | Mean age was 32.4 years (SD: 11.2 years).Two of the seven pregnant women died |
| 9 | Joon A 2015 | Mangalore, Maharashtra | 958 | 91 | 9.5 | High seropositivity in 21-25 years. Four pregnant women with HEV had fulminant hepatitis and no deaths reported. |

| **R.No** | **Author/Year of publication** | **Location** | **# Acute viral hepatitis cases included (N)** | **# positive for HEV (n)** | **% positive for HEV (n/N)*100** | **Remarks** |
| --- | --- | --- | --- | --- | --- | --- |
| 10 | Kaur M 2017 | Amristar, Punjab | 95 | 71 | 74.7 | Most HEV cases were in 21-30 years age group. Biomodal peak in seasonality (Monsoon & Winter) |
| 11 | Pathak R 2018 | Madhya Pradesh and Chhattisgarh | 1369 | 341 | 24.9 | 243 of 335 HEV cases (72.5%) were in the age group of 15-45 years. All 22 HEV sequences belong to genotype 1 (subgroup 1a and 1f) |
| 12 | Murhekar MV 2018 | 51 VRDL labs | 24,000 | 3,865 | 16.1 | 76.9% of HEV patients were aged 20 years |
| 13 | Samaddar 2019 | Mumbai, Maharashtra | 675 | 65 | 9.6 | 23 of the 244 pregnant women with AVH had HEV infection |
| 14 | Kalita D 2020 | Rishikesh, Uttarakhand | 617 | 173 | 28.0 | Median age was 28 years. Of the seven pregnant women positive for HEV, four had fulminant hepatitis and one died. |
| 15 | Bansal Y 2022 | Chandigarh, Punjab | 5319 | 795 | 14.9 | Seasonality showed bimodal distribution (winter and monsoon).  79.5% of HEV cases were adults |
| 16 | Palewar MS 2022 | Pune, Maharashtra | 1807 | 154 | 8.5 | Seropositivity was high in 20-30 years age group. |

**Table 3: Profile of studies on seroprevalence of IgG antibodies against hepatitis E virus (HEV) infection in India**

| **Author** | **Year of publication** | **Location** | **Study setting** | **Study population** | **Total samples** | **Laboratory test for IgG** | **Seroprevalence in %** |
| --- | --- | --- | --- | --- | --- | --- | --- |
| Arankalle VA | 1995 | Pune | Archived samples from college/school, health facility & blood donors | Male students (3-20y)  Both boys/girls (<3y)  Male donors (>18y) | 1982: 485  1992: 664 | ELISA as per methods by Tsarev SA et al | 1982: 18  1992: 25 |
| Aggarwal R | 1997 | Lucknow | Health facility | Children aged 3m to 18y and adults | 95 (75 children +20 adults) | Abbot | Children: 63  Adults: 50 |
| Arankalle VA | 2000 | Pune | Rural and Urban, community-based | School children, college students & blood donors | Rural: 1710  Urban: 2381 | ELISA as per methods by Tsarev SA et al | Urban: 9.2  Rural: 14 |
| Das K | 2000 | New Delhi | Health facility | Healthy volunteers | 500 | EIA by Genelabs diagnostics, Singapore | 35.6 |
| Mathur P | 2001 | Delhi | Health facility | Children aged 6 months to 10 y | 2070 | In-house ELISA | Rural: 23.8  Urban: 28.7 |
| Murhekar M | 2002 | Andaman Nicobar | Community survey | Four tribes of all age groups | 1989: 240  1999: 814 | ELISA as per methods by Tsarev SA et al | 1989: 22.9  1999: 50.4 |
| Daniel HD | 2004 | Vellore | Health facility | Blood donors, antenatal women & pre-operative individuals negative for HBsAg and antibody to hepatitis C virus without liver disease | 600 | Genelabs Diagnostics,  Singapore | Overall: 4.0 |

| **Author** | **Year of publication** | **Location** | **Study setting** | **Study population** | **Total samples** | **Laboratory test for IgG** | **Seroprevalence in %** | | |
| --- | --- | --- | --- | --- | --- | --- | --- | --- | --- |
| Amarapurkar D | 2008 | Mumbai | Community railway colony | General population | 1163 | ELISA | 35.8 | | |
| Vivek R | 2009 | Vellore | Community survey (rural & urban) | General population aged 1 to 40 years | Rural:1114  Urban: 1135 | Genelabs Diagnostics,  Singapore (MP Bio) |  | Urban | Rural |
|  |  |  |  |  |  |  | 1-5 | 2.9 | 0.6 |
|  |  |  |  |  |  |  | 6-15 | 8.9 | 3.4 |
|  |  |  |  |  |  |  | 16-25 | 23.6 | 9.2 |
|  |  |  |  |  |  |  | 26-40 | 35.5 | 20.5 |
| Begum N | 2009 | Delhi | Antenatal Clinic | Pregnant women | 300 | Gene labs Diagnostics, Singapore | 33.7 | | |
| Kotwal | 2014 | 11 sites | Army training centres | Trainees | 3992 | ELISA (did not mention manufacturer) | 17 | | |
| Katiyar H | 2018 | Lucknow | Blood bank | Adults aged 30-63 y (96.8% male) | 633 | Wantai | 60.5 | | |
| Tripathy AS | 2018 | Pune | Blood bank | Samples negative for Hepatitis B, C & HIV | 2447 | In-house ELISA | 17.7 | | |

**Figure 1: Seroprevalence of hepatitis E virus infection in India by state, 2021**

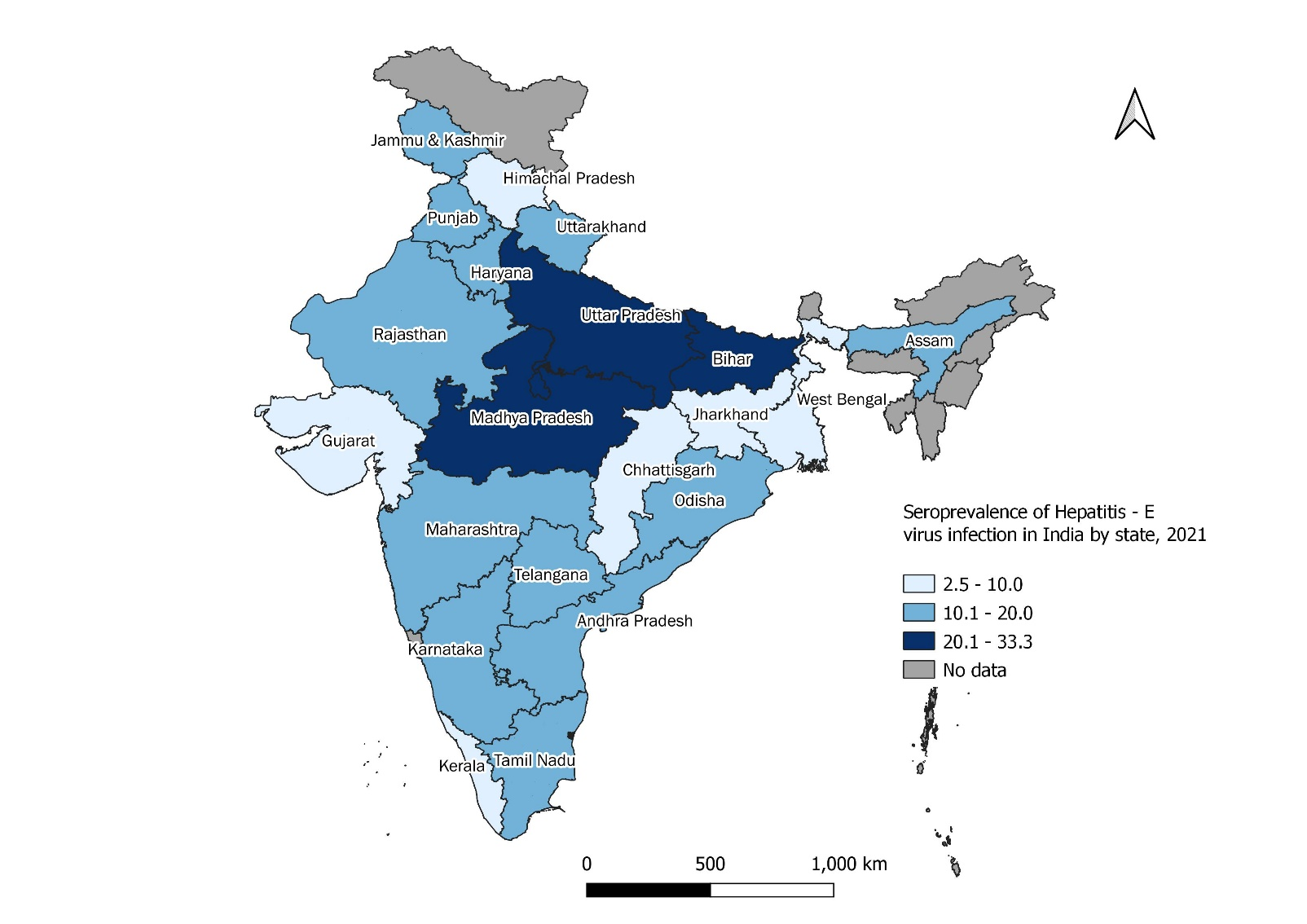

**Figure 2: Age-specific seropositivity of IgG antibodies against HEV infection in India, by state, 2021**

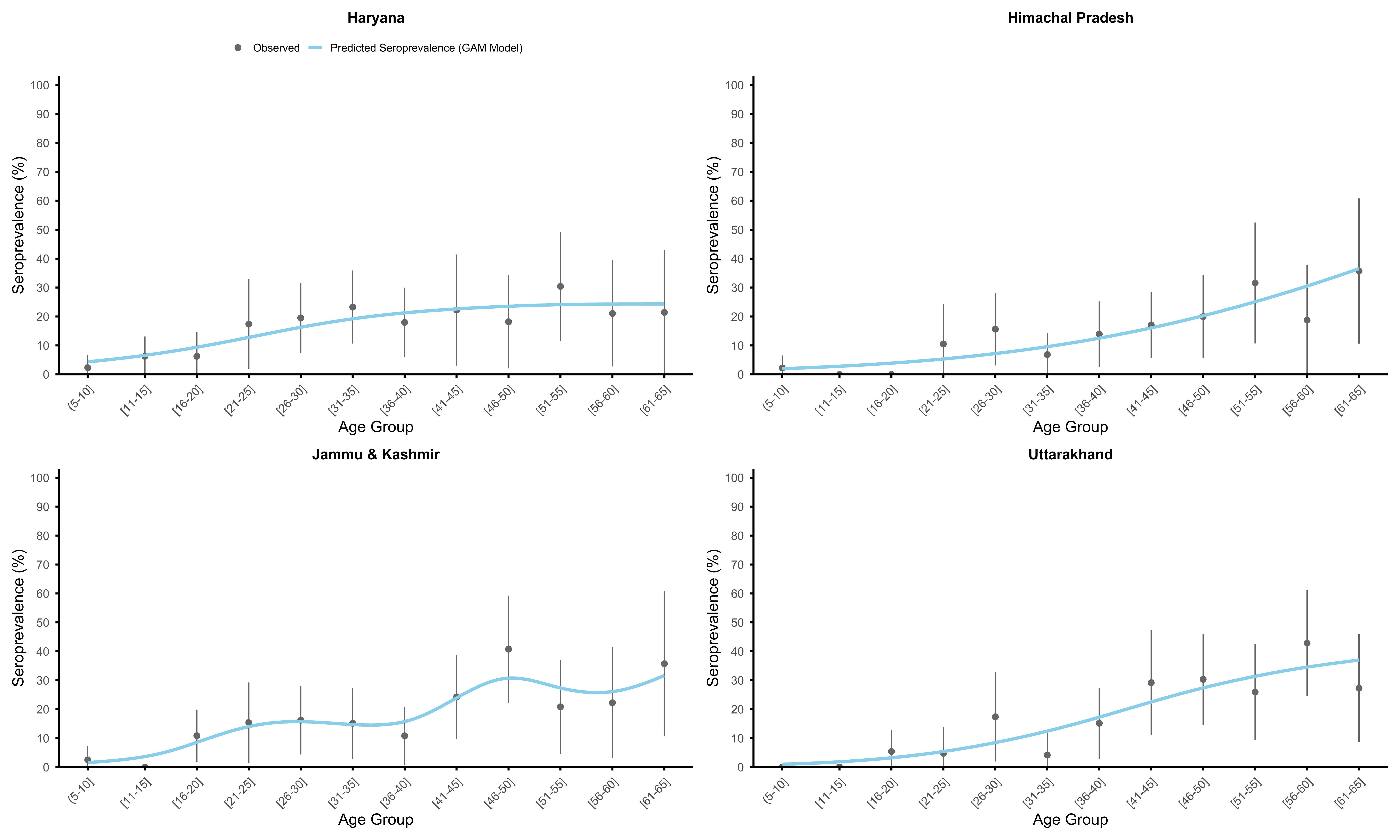

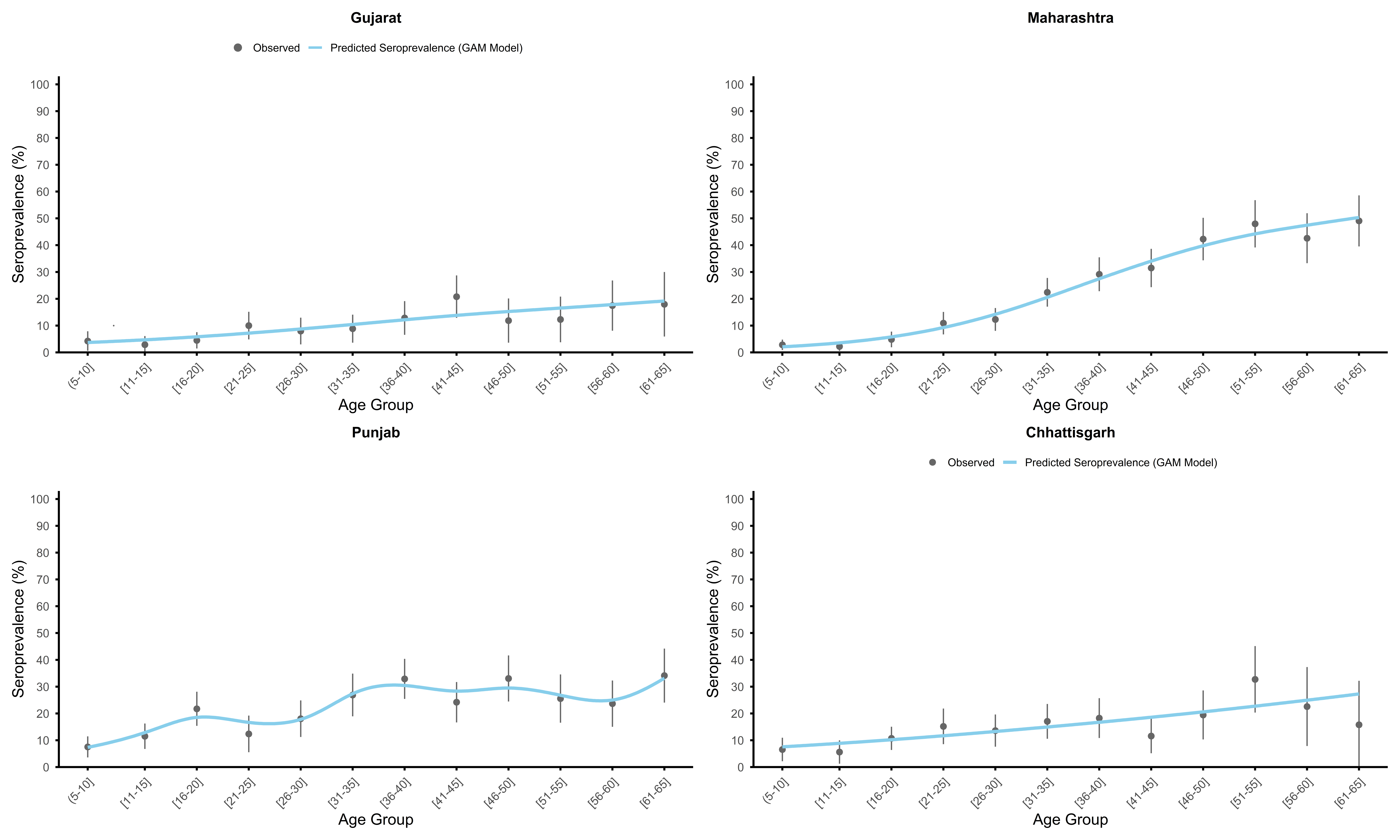

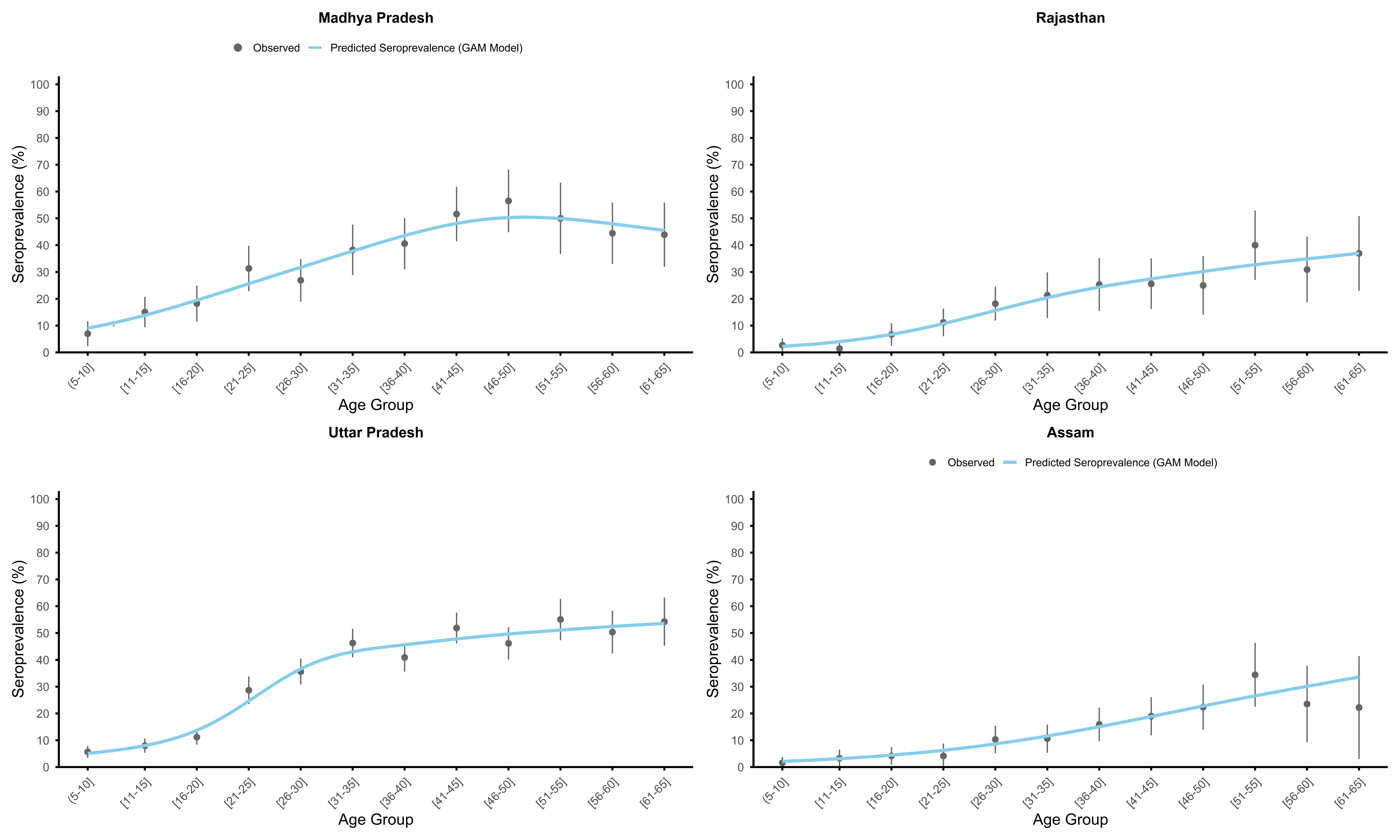

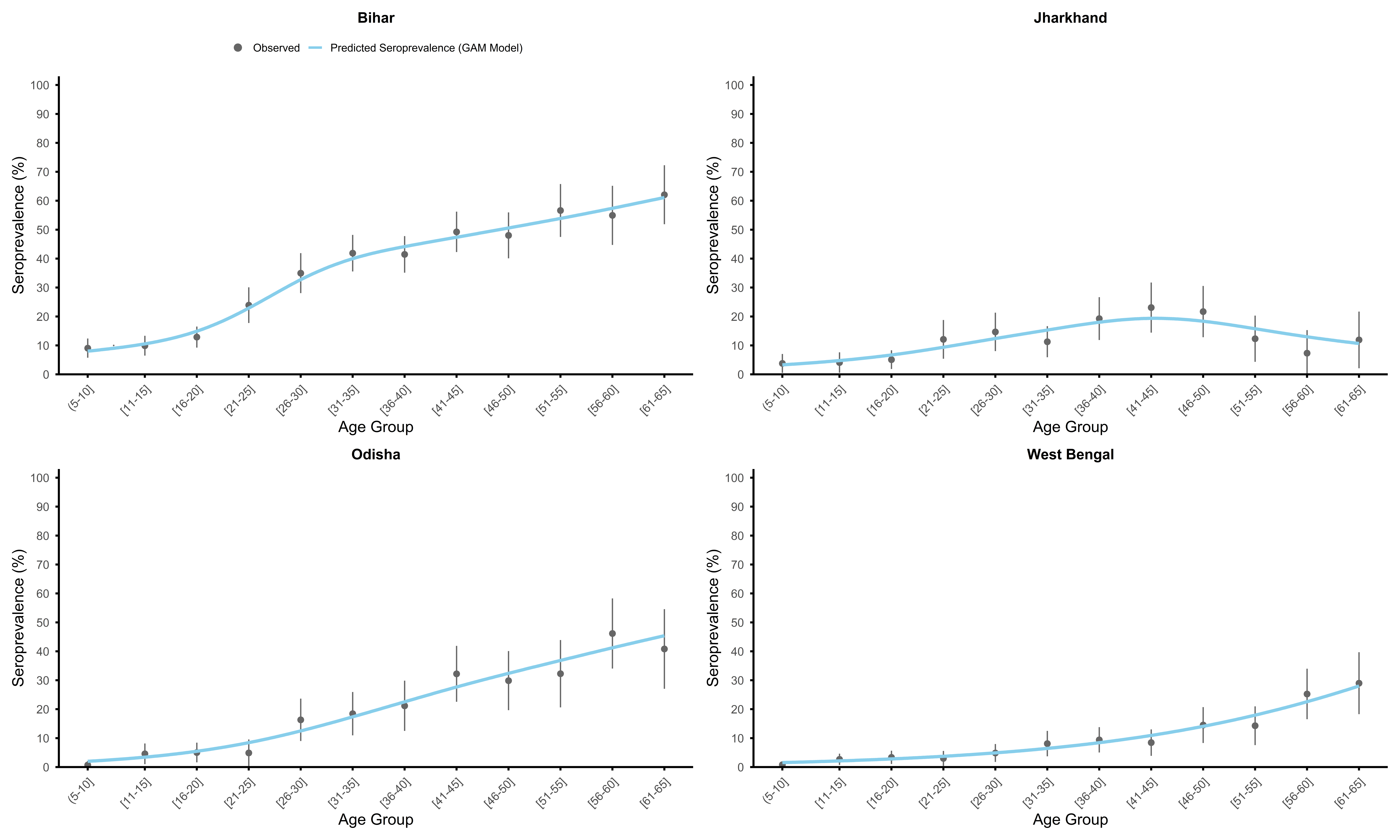

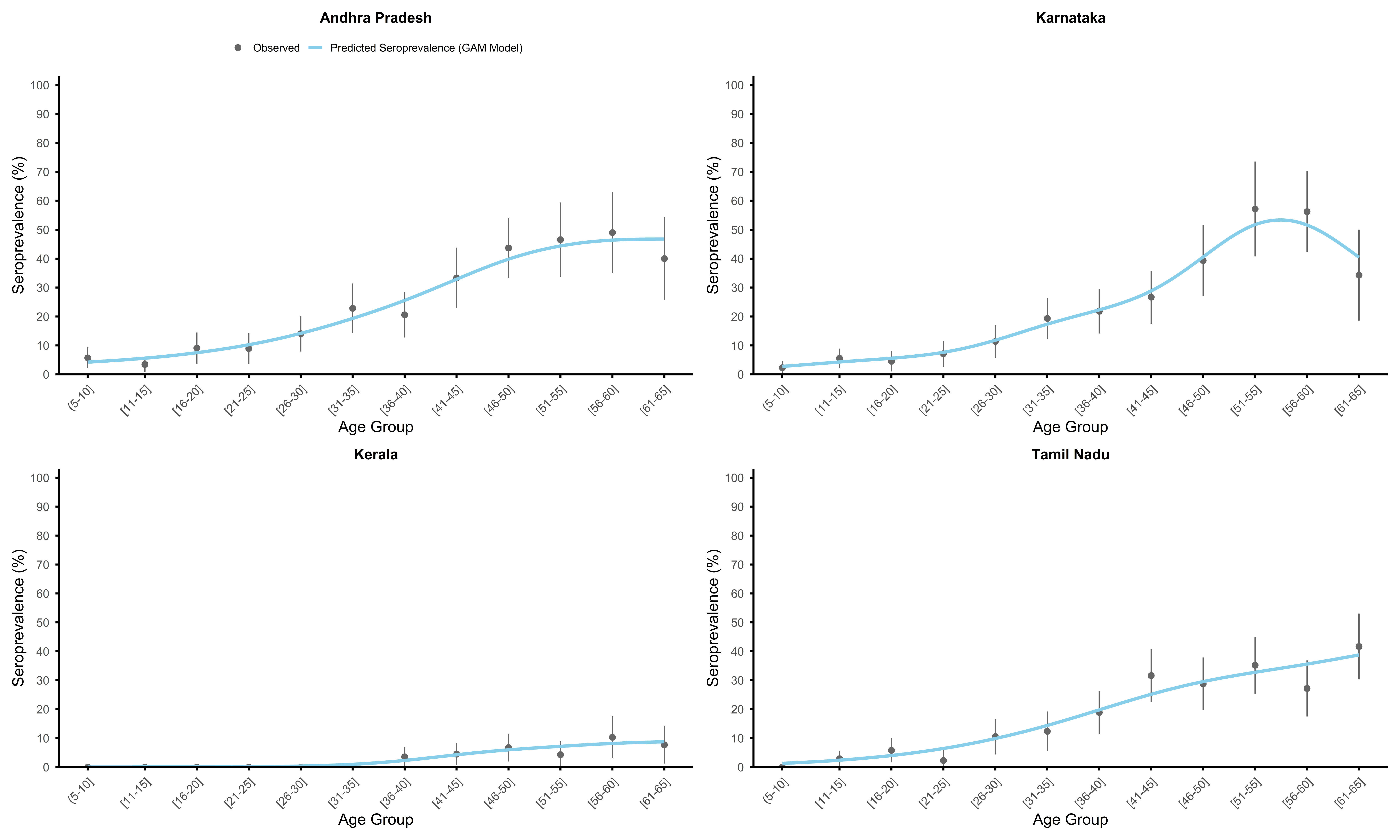

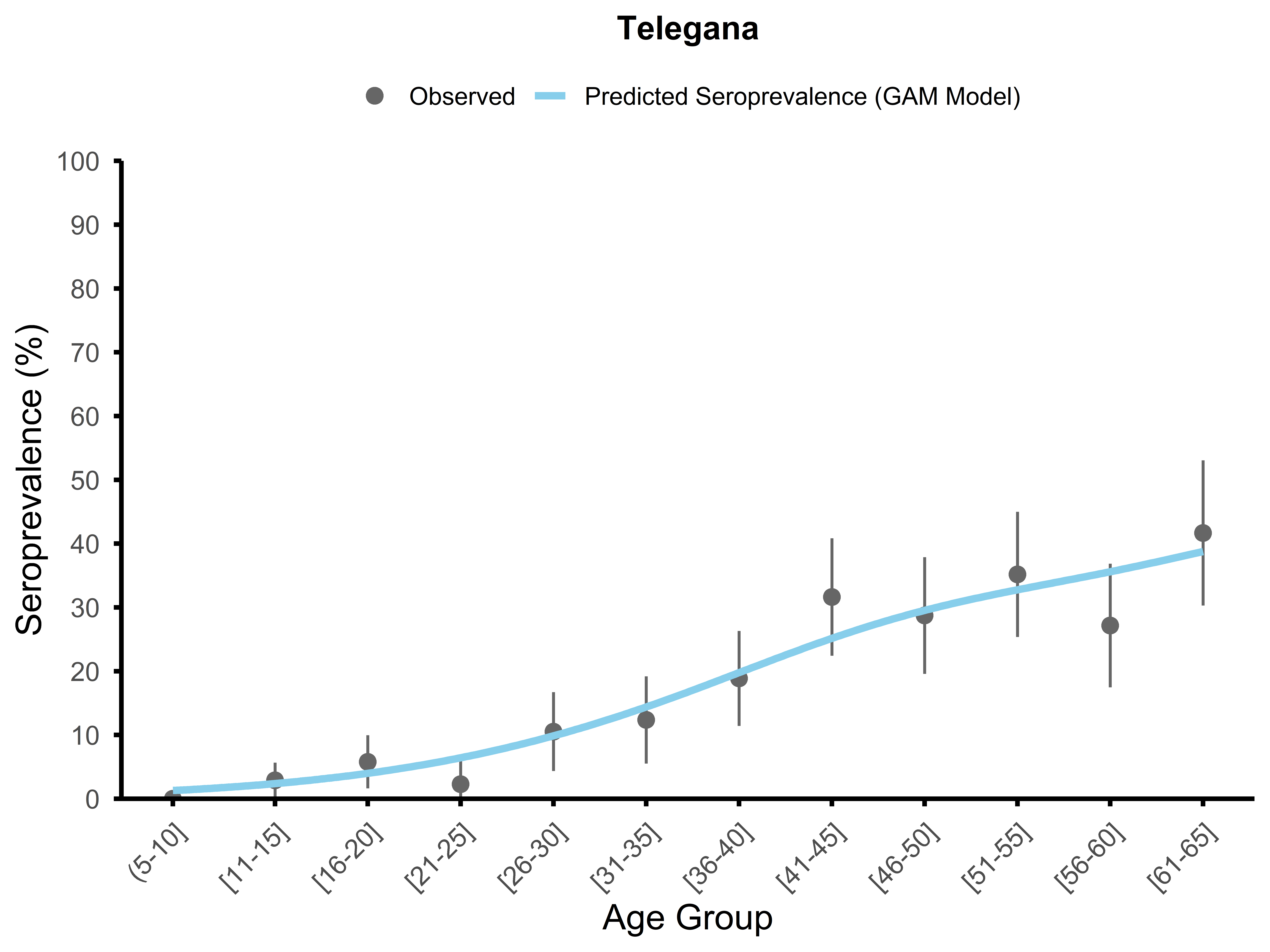

**Table 4: Quality assurance of laboratory testing**

| **Results of the initial test** | **Results of the repeat test** | | | **Total** |
| --- | --- | --- | --- | --- |
|  | Positive | Negative | Borderline |  |
| Positive | 268 | 6 | 0 | 274 |
| Negative | 15 | 1144 | 7 | 1166 |
| Borderline | 2 | 1 | 0 | 3 |
| Total | 285 | 1151 | 7 | 1443 |

**Table 5:** **National Family Health Survey data on sanitation and Human Development Index (HDI) score**

|  | % households with any toilet or latrine facility | | | | | HDI score (2017-2018) | HEV seropositivity % |
| --- | --- | --- | --- | --- | --- | --- | --- |
|  | NFHS-1 | NFHS-2 | NFHS-3 | NFHS-4 | NFHS-5 |  |  |
| Kerala | 70.9 | 85.2 | 96.1 | 99.2 | 99.7 | 0.775 | 2.5 |
| West Bengal | 40.4 | 44.8 | 59.6 | 74.9 | 88.0 | 0.674 | 7.2 |
| Punjab | 36.7 | 51.4 | 70.8 | 92.9 | 97.2 | 0.738 | 20.0 |
| Uttarakhand | NA | NA | NA | NA | 93.6 | 0.758 | 15.2 |
| Himachal Pradesh | 12.6 | 26.7 | 46.4 | 85.7 | 93.5 | 0.761 | 3.2 |
| Jammu and Kashmir | 19.1 | 51.1 | 61.7 | 79.3 | 94.3 | 0.663 | 11.7 |
| Telangana | NA | NA | NA | 69.0 | 87.3 | 0.705 | 10.9 |
| Tamil Nadu | 29.4 | 34.0 | 42.9 | 61.7 | 77.5 | 0.738 | 15.8 |
| Andhra Pradesh | 24.4 | 27.3 | 42.4 | 61.3 | 83.7 | 0.648 | 19.1 |
| Gujarat | 35.8 | 44.9 | 54.6 | 71.0 | 80.7 | 0.698 | 8.3 |
| Haryana | 26.9 | 39.0 | 52.4 | 89.8 | 96.6 | 0.724 | 15.8 |
| Karnataka | 31.2 | 38.6 | 46.5 | 65.8 | 82.3 | 0.706 | 14.7 |
| Rajasthan | 19.8 | 27.8 | 30.8 | 54.0 | 77.5 | 0.638 | 15.1 |
| Chhattisgarh | NA | NA | 18.7 | 41.3 | 84.7 | 0.629 | 7.5 |
| Odisha | 12.2 | 13.5 | 19.3 | 35.0 | 66.1 | 0.649 | 18.4 |
| Assam | 49.6 | 63.0 | 76.4 | 88.9 | 95.8 | 0.651 | 13.0 |
| Maharashtra | 40.8 | 45.9 | 52.9 | 71.2 | 82.6 | 0.750 | 19.7 |
| Madhya Pradesh | 21.3 | 22.2 | 27.0 | 45.8 | 73.8 | 0.616 | 33.3 |
| Jharkhand | NA | NA | 22.6 | 30.0 | 66.4 | 0.618 | 6.6 |
| Bihar | 16.5 | 16.8 | 25.2 | 33.5 | 61.1 | 0.551 | 28.7 |
| Uttar Pradesh | 22.9 | 26.5 | 33.1 | 45.8 | 77.1 | 0.592 | 31.0 |
| India | 30.3 | 35.9 | 44.6 | 61.1 | 80.6 | 0.672 | 16.9 |

**Table 6: Comparison of demographic characteristics of the study population with the 2011 census data**

| **Characteristics** | **N= 28741**  **n (%)** | **Census 2011**  **%** |
| --- | --- | --- |
| **Age in years** |  |  |
| 6 to 9 | 2862 (10.0) | 9.4 |
| 10 -17 | 5759 (20.0) | 19.1 |
| 18 – 44 | 12430 (43.2) | 47.6 |
| 45 – 60 | 5483 (19.1) | 15.8 |
| > 60 | 2207 (7.7) | 8.1 |
| **Gender** |  |  |
| Male | 13673 (47.6) | 51.5 |
| Female | 15036 (52.3) | 48.5 |
| **Area of residence** |  |  |
| Rural | 21625 (75.2) | 68.8 |
| Urban | 7116 (24.8) | 31.2 |
